# The modifying role of school experiences in the association between adverse childhood experiences and anxiety and depression: data from two birth cohorts in the UK and Brazil

**DOI:** 10.64898/2026.12.03.26369561

**Authors:** Ana Gonçalves Soares, Bushra Farooq, Hannah J Jones, Amy Shakeshaft, Ian Penton-Voak, Luciana Tovo-Rodrigues, Iná S Santos, Frances Rice, Joseph Murray, Alicia Matijasevich, Laura D Howe

## Abstract

**Aim:** This study aimed to assess whether poor school experiences moderate the associations between adverse childhood experiences (ACEs) and anxiety and depression using data from two different socioeconomic and cultural settings.

**Methods:** Data from birth cohorts in the UK (n=6,906) and in Brazil (n=3,234) were used. The associations of ten family-based ACEs and up to nine school experiences (including bullying victimisation and school environment) with anxiety and depression in early adulthood were assessed using logistic regression, adjusted for potential confounders. Interactions between ACEs and school experiences were explored to assess whether school experiences modified the associations between ACEs and anxiety and depression.

**Results:** The prevalence of ACEs, poor school experiences and anxiety was higher in Brazil than in the UK. ACEs and poor school experiences were associated with higher risk of anxiety and depression in both cohorts, with stronger associations observed in Brazil. E.g., the association between 4+ ACEs and anxiety was OR 1.90 (95% confidence interval 1.36, 2.64) in the UK and 6.29 (4.66, 8.49) in Brazil. Although generally people experiencing both ACEs and poor school experiences had the highest odds of anxiety and depression, there was little evidence of moderation of the effects of ACEs on mental health by school experiences, though moderation results were less consistent in Brazil.

**Conclusions:** The associations of ACEs and poor school experiences with anxiety and depression were stronger in Brazil, a more socioeconomically deprived setting. We found little evidence that poor school experiences exacerbated the mental health impact of ACEs.

**Highlights:**

- ACEs and poor school experiences were associated with higher anxiety and depression
- Associations between ACEs and mental health were stronger in Brazil than in the UK
- There was little evidence of moderation of the effects of ACEs by school experiences

## Background

Adverse childhood experiences (ACEs) are common, and nearly 60% of children experience at least one ACE, such as child abuse or neglect, before the age of 18 years.^[1]^ ACEs have been consistently associated with increased risk of multiple adverse health outcomes, including mental health disorders,^[2]^ which are one of the leading causes of the global health-related burden.^[3]^ Major depressive disorder and anxiety disorders are the most prevalent and have the highest age-standardised disability-adjusted life years (DALYs) rate among mental health disorders, with anxiety having the greatest increase in DALYs since 1990.^[3]^

A meta-analysis of 62 prospective longitudinal studies has shown that ACEs are robustly associated with anxiety (pooled odds ratio (OR) 1.78; 95% confidence interval (95%CI) 1.45, 2.11) and depression (OR 1.61; 95%CI 1.45, 1.76), and the vast majority of the evidence comes from adults and from high-income countries (HICs).^[4]^ Less is known about how the association between ACEs and mental health compares in low- and middle-income countries (LMICs),^[5]^ where the majority of the world’s children reside, and about this association in adolescence/early adulthood, when most mental health disorders usually emerge.^[6]^

ACEs have also been associated with lower academic achievement, grade repetition and school absenteeism,^[7, 8]^ potentially due to their association with decreased school involvement and increased school disengagement.^[9]^ School experiences have been shown to be associated with mental health in adolescents; for example, those with greater sense of school belonging had lower risk of depression, particularly in females,^[10]^ whilst those who were involved in bullying (as victims, perpetrators or both) or felt unsafe at school had worse mental health.^[11, 12]^ Reflecting appropriate expansion in the concept of childhood adversity away from the limited list of events originally defined as ACEs,^[13]^ studies increasingly incorporate bullying as an ACE.^[14]^ However, adverse experiences encountered in different environments may mitigate or compound the effects of each other. Positive relationships with teachers and other school staff may promote mental health resilience in the face of adversity at home,^[15]^ and contrastingly, difficult experiences at school could exacerbate the mental health consequences of family adversity.^[16]^ A recent cross-sectional study involving 1,868 adults in Wales found that in individuals with 4+ ACEs, the adjusted prevalence of current mental illness was 19% in those reporting having not been bullied at school and having higher school belongingness, and 44% in those reporting both having been bullied and having lower school belongingness.^[16]^

This study aimed to explore whether school experiences, including bullying victimisation and perception of the school environment, moderate the associations between family-based ACEs (hereafter referred to as ACEs) and anxiety and depression using data from two birth cohorts from different socioeconomic and cultural settings: the United Kingdom (UK) and Brazil. We also explored whether associations differed by sex.

## Methods

### Setting

Data from the Avon Longitudinal Study of Parents and Children (ALSPAC), in the UK, and the 2004 Pelotas Birth Cohort, in Brazil, were used. ALSPAC is an ongoing longitudinal study which recruited pregnant women in the Avon region of South-West England, who were due to give birth between 1 April 1991 and 31 December 1992.^[17–19]^ The initial number of pregnancies enrolled was 14,541, resulting in 14,062 live births. After further attempt to bolster the initial sample with eligible cases who had failed to join the study originally, further 913 children were enrolled, resulting in 15,447 pregnancies, from which 14,901 children were alive at 1 year of age. Children, mothers and their partners have been followed up repeatedly ever since. The study website contains details of all the data that is available through a fully searchable data dictionary and variable search tool (http://www.bristol.ac.uk/alspac/researchers/our-data/).

The 2004 Pelotas Birth Cohort is a population-based study which recruited all live babies born from 1 January to 31 December 2004 to women living in the urban area of the city of Pelotas, in the South of Brazil, and a total of 4,231 newborns were included in the cohort.^[20, 21]^ Participants were assessed at birth, across childhood and in adolescence via questionnaires and clinic assessments.^[20, 21]^ The questionnaires and interviewer guides from all follow-up visits are available online (in Portuguese) at [http://www.epidemio-ufpel.org.br/site/content/coorte_2004/questionarios.php].

### Adverse childhood experiences (ACEs)

We used information on ten ACEs comprising family-based adversities up to 18 years: physical abuse, sexual abuse, emotional abuse, physical neglect (Pelotas only), emotional neglect, domestic violence, parental separation, substance abuse by the parents, parental mental illness or suicide attempt, and parental criminal conviction. Although bullying is often considered an ACE, in this study it was considered as part of school experiences, given it most commonly takes place at school.^[22]^ Detailed information on the ACEs, including questions used to derive each ACE and sources, is available in supplementary material (supplementary text and Supplementary Table 1).

In the primary analyses ACEs were assessed individually and as a cumulative score. Given previous research has found differing associations of threat and deprivation ACEs ^[23]^ and of maltreatment and household dysfunction ACEs ^[24, 25]^ with later mental health, we explored these classifications in secondary analyses. Details on which ACEs were included in each of these classifications are in supplementary material.

### School experiences

Questions on school experiences, which included perception of the school environment (hereafter referred to as school environment) and bullying victimisation, were asked in both cohorts at around 11 years of age. Given many of the questions about the school environment were very similar, an exploratory factor analysis was conducted and the factors obtained were used in the analysis to represent the school environment (more details in statistical analysis and supplementary material). Bullying victimisation was used in the main analysis and bullying sub-types were used in secondary analysis. More details on the questions used in each cohort to assess school experiences are presented in supplementary material (supplementary text and Supplementary Table 2).

### Anxiety and depression

Anxiety and depression were measured at 18 years and analysed as separate outcomes. In ALSPAC, anxiety and depression were assessed using a self-administered computerised revised Clinical Interview Schedule (CIS-R) questionnaire.^[26]^ The CIS-R can be used to assign ICD-10 [International Classification of Diseases 10^th^ revision] diagnoses of anxiety and depressive disorder.^[27]^ Anxiety was considered any of the following: generalised anxiety disorder, panic disorder, or phobia anxiety disorders (agoraphobia, social phobia, and specific phobia). In the 2004 Pelotas Birth Cohort, the Mini International Neuropsychiatric Interview (MINI) was used. The MINI is a brief structured interview that assesses DSM [Diagnostic and Statistical Manual of Mental Disorders] and ICD-10 mental disorders, including anxiety disorders and depression, and is well-validated and widely used globally.^[28]^ The Portuguese adaptation of the MINI has been validated for use in Brazil.^[29]^

### Confounders

Factors which are known or plausible determinants of ACEs, school experiences, and mental health disorders were considered as confounders. These included maternal parity, social class, mother’s age at delivery, mother’s highest educational qualifications, financial difficulties, maternal and child ethnicity, and sex. In analyses using financial difficulties as an ACE (in the deprivation score), this was not considered a confounder. Analyses were also adjusted for age at outcome assessment.

Details on how confounders were assessed in each cohort are described in supplementary material.

### Statistical analysis

The analysis plan was pre-registered in Open Science Framework (https://osf.io/xenw5). Deviations from the protocol are reported in supplementary material.

The analytical sample was restricted to those with information on at least one ACE and one school experience. Analyses were performed in each cohort separately using imputed data (main analysis) and complete cases (sensitivity analysis). Details on the imputation are described below.

To assess the school environment, an exploratory factor analysis was conducted. A similar procedure has been previously used in ALSPAC with school experiences at age 14.^[30]^ Before analysis, questions were reverse coded where necessary so that a higher score represented a poorer school experience. Promax oblique rotation was used, allowing factors to be correlated, and the rotated solution was deemed adequate based on eigenvalue > 1 and Kaiser-Meyer-Olkin (KMO) > 0.6. The obtained latent factors were named according to their underlying construct and standardised for analysis. For data visualisation, the score was divided into ≤ 25^th^ percentile and ≥75^th^ percentile, representing better and poor school experiences, respectively.

Logistic regression models, adjusted for the confounders defined above, were used to assess the associations of ACEs and school experiences with anxiety and depression. For associations between ACEs and school environment, multivariable linear regression models were used, with the factor scores as outcomes. To compare associations between ALSPAC and Pelotas, a Wald test for difference between log ORs was used. Interaction terms between ACEs and school experiences were included to assess whether school experiences moderated the association between ACEs and mental health. Since interactions can be scale-dependent,^[31]^ we explored them in both the multiplicative (OR) and additive (risk difference) scales by using logistic and linear regressions, respectively. We also assessed the association between mutually exclusive categories of ACEs and school experiences (no ACEs and better school experiences (reference), ACEs only, poor school experiences only, and both ACEs and poor school experiences) with anxiety and depression using multivariable logistic regression.

Given the well-known existence of sex differences in the occurrence of ACEs, school experiences (particularly bullying) and mental health, we also explored whether associations differed by sex by including an interaction term between ACEs and sex (for the associations between ACEs and mental health), and between ACEs, sex and school experiences (for the analyses assessing effect modification by school experiences in the association between ACEs and mental health). These were also explored in both the multiplicative and additive scales. For completeness, analyses were stratified by sex, and results were presented for males and females separately, along with the p-value for interaction by sex.

Although multiple associations were assessed, we did not correct for multiple testing since the analyses performed are not independent and we did not rely on p-value thresholds. Instead, results were interpreted based on the magnitude and direction of their associations and confidence intervals.

Statistical analyses were performed in Stata 19.5 and R version 4.6.0.

### Missing data

Multiple imputation by chained equations (MICE) was used to deal with missing data under the missing at random (MAR) assumption. Missing confounders, ACEs, school experiences and outcomes were imputed. The imputation models included all the variables in the analytical model (exposures, moderators, outcomes and confounders), interactions between exposures and moderators, and additional auxiliary variables that predict missingness. Details on the auxiliary variables are described in supplementary material. Imputation models were stratified by sex, and a total of 50 imputed datasets with 20 iterations were generated. Imputations were performed using the mice package in R. Results were pooled using Rubin’s rule.

### Patient and Public Involvement and Engagement (PPIE)

The role of social mechanisms in the association between ACEs and mental health has been discussed with the Triple A Young Person Advisory Group (YPAG). School experiences have been highlighted by the young people as an important factor contributing to their lived experience of anxiety and were therefore chosen to be the focus of this manuscript. More information on PPIE is described in supplementary material.

## Results

In the main analysis, data from 6,906 participants in ALSPAC and 3,234 participants in Pelotas were used, and in the complete case analysis, data from up to 3,234 and 2,362 participants, respectively, were used. The flow of participants is presented in Supplementary Figures 1 and 2. The characteristics of the participants in the complete case and multiple imputed datasets are described in Table 1. In both cohorts, about half of the participants were female and the majority were of White ethnicity, with a higher proportion in ALSPAC. Mothers had higher level of education, lower parity, older age at delivery, and lower prevalence of financial difficulties in ALSPAC compared to Pelotas. The amount of missing data in each study is presented in Supplementary Table 3. The characteristics of the participants included and not included in the complete case analysis due to missing data are presented in Supplementary Table 4.

**Table 1.** Characteristics of the participants in the complete case and multiple imputed analyses in ALSPAC and the 2004 Pelotas Birth Cohort.

|  | **ALSPAC** |  | **2004 Pelotas** |  |
|  | **Complete cases<br>(n = 3,234)** | **Imputed data<br>(n = 6,906)** | **Complete cases<br>(n = 2,362)** | **Imputed data<br>(n = 3,234)** |
|---|---|---|---|---|
| Female, % (95%CI) | 56.7 (55.0, 58.4) | 52.4 (51.2, 53.6) | 50.0 (48.0, 52.0) | 49.1 (47.4, 50.1) |
| Ethnicity, % (95%CI) |  |  |  |  |
| White | 96.5 (95.8, 97.1) | 93.7 (92.9, 94.6) | 67.0 (65.0, 68.8) | 67.8 (66.2, 69.4) |
| Non-White | 3.5 (2.9, 4.1) | 6.3 (5.4, 7.1) |  |  |
| Black |  |  | 13.4 (12.1, 14.8) | 12.7 (11.5, 13.8) |
| Brown |  |  | 14.2 (12.9, 15.7) | 14.2 (13.0, 15.4) |
| Other |  |  | 5.4 (4.6, 6.4) | 5.3 (4.6, 6.1) |
| Maternal ethnicity, % (95%CI) |  |  |  |  |
| White | 98.3 (97.8, 98.7) | 96.3 (95.6, 97.0) | 62.7 (60.8, 64.7) | 62.7 (61.1, 64.4) |
| Non-White | 1.7 (1.3, 2.2) | 3.7 (3.0, 4.4) |  |  |
| Black |  |  | 17.0 (15.5, 18.5) | 16.7 (15.4, 18.0) |
| Brown |  |  | 19.3 (17.8, 20.9) | 19.5 (18.1, 20.9) |
| Other |  |  | 1.0 (0.6, 1.5) | 1.1 (0.7, 1.4) |
| Maternal education, % (95%CI) |  |  |  |  |
| Low | 9.0 (8.1, 10.1) | 12.8 (12.0, 13.7) | 53.3 (51.3, 55.3) | 54.9 (53.2, 56.6) |
| Medium | 70.5 (68.9, 72.0) | 70.6 (69.4, 71.7) | 36.0 (34.1, 38.0) | 35.1 (33.4, 36.7) |
| High | 20.5 (19.1, 21.9) | 16.6 15.7, 17.5) | 10.7 (9.5, 12.0) | 10.0 (9.0, 11.1) |
| Maternal age, mean (SD) | 29.6 (4.46) | 29.1 (4.74) | 26.5 (6.84) | 26.3 (6.87) |
| Maternal parity, % (95%CI) |  |  |  |  |
| 1 | 48.9 (47.1, 50.6) | 46.9 (45.6, 48.1) | 39.2 (37.2, 41.2) | 39.8 (38.1, 41.5) |
| 2 | 35.7 (34.0, 37.3) | 35.6 (34.5, 36.8) | 27.9 (26.1, 29.7) | 27.3 (25.8, 28.9) |
| 3 | 11.9 (10.8, 13.1) | 13.1 (12.2, 13.9) | 16.1 (14.7, 17.7) | 15.9 (14.6, 17.1) |
| 4 | 3.0 (2.4, 3.6) | 3.4 (3.0, 3.9) | 7.8 (6.8, 9.0) | 8.0 (7.1, 9.0) |
| 5+ | 0.6 (0.4, 0.9) | 1.0 (0.7, 1.2) | 9.0 (7.9, 10.2) | 9.0 (8.0, 9.9) |
| Social class, % (95%CI) |  |  |  |  |
| I | 4.8 (4.1, 5.6) | 4.2 (3.7, 4.7) |  |  |
| II | 28.6 (27.0, 30.1) | 25.4 (24.3, 26.5) |  |  |
| III (non-manual) | 28.3 (26.8, 29.9) | 26.4 (25.3, 27.6) |  |  |
| III (manual) | 23.9 (22.5, 25.4) | 26.3 (25.2, 27.4) |  |  |
| IV | 11.7 (10.6, 12.8) | 13.7 (12.8, 14.6) |  |  |
| V | 2.7 (2.2, 3.3) | 3.9 (3.4, 4.5) |  |  |
| Wealth score, % (95%CI) |  |  |  |  |
| 1<sup>st</sup> quintile (lowest) |  |  | 18.6 (17.1, 20.2) | 19.6 (18.1, 21.0) |
| 2<sup>nd</sup> quintile |  |  | 19.4 (17.9, 21.1) | 19.3 (17.8, 20.8) |
| 3<sup>rd</sup> quintile |  |  | 20.5 (18.9, 22.2) | 20.5 (19.0, 22.0) |
| 4<sup>th</sup> quintile |  |  | 21.2 (19.6, 22.9) | 21.0 (19.5, 22.5) |
| 5<sup>th</sup> quintile (highest) |  |  | 20.3 (18.7, 21.9) | 19.6 (18.1, 21.0) |
| Financial difficulties, % (95%CI) | 2.9 (2.3, 3.5) |  | 18.1 (16.6, 19.7) | 19.6 (18.2, 21.0) |
| Physical abuse, % (95%CI) | 18.1 (16.7, 19.6) | 20.1 (18.7, 21.5) | 17.7 (16.2, 19.3) | 17.8 (16.5, 19.1) |
| Sexual abuse, % (95%CI) | 5.7 (4.9, 6.5) | 5.5 (4.9, 6.1) | 7.5 (6.5, 8.7) | 7.5 (6.6, 8.4) |
| Emotional abuse, % (95%CI) | 21.1 (19.7, 22.7) | 24.3 (23.0, 25.5) | 37.3 (35.4, 39.3) | 36.7 (35.0, 38.4) |
| Physical neglect, % (95%CI) |  |  | 18.1 (16.6, 19.7) | 18.2 (16.9, 19.6) |
| Emotional neglect, % (95%CI) | 22.4 (20.9, 23.9) | 25.0 (23.5, 26.5) | 28.7 (26.9, 30.6) | 28.6 (27.1, 30.2) |
| Domestic violence, % (95%CI) | 17.4 (16.0, 18.8) | 23.0 (21.7, 24.2) | 20.4 (18.8, 22.1) | 21.1 (19.7, 22.5) |
| Parental separation, % (95%CI) | 25.9 (24.3, 27.5) | 31.1 (29.7, 32.4) | 39.5 (37.5, 41.5) | 40.2 (38.5, 41.9) |
| Parental substance abuse, % (95%CI) | 9.7 (8.7, 10.8) | 13.9 (12.7, 15.1) | 20.1 (18.5, 21.8) | 20.6 (19.2, 22.1) |
| Parental mental illness, % (95%CI) | 47.5 (45.7, 49.3) | 49.5 (48.2, 50.9) | 25.1 (23.4, 27.0) | 25.7 (24.2, 27.3) |
| Criminal conviction, % (95%CI) | 6.8 (5.9, 7.8) | 9.7 (8.7, 10.6) | 8.0 (6.9, 9.2) | 9.3 (8.2, 10.3) |
| ACE score, % (95%CI) |  |  |  |  |
| 0 | 28.2 (26.7, 29.8) | 19.6 (18.5, 20.7) | 24.6 (22.9, 26.4) | 23.8 (22.4, 25.3) |
| 1 | 28.0 (26.4, 29.5) | 25.9 (24.7, 27.2) | 23.2 (21.5, 24.9) | 22.2 (20.7, 23.6) |
| 2 | 20.8 (19.4, 22.2) | 21.2 (20.0, 22.4) | 16.0 (14.6, 17.6) | 16.2 (14.9, 17.5) |
| 3 | 12.1 (11.0, 13.3) | 14.2 (13.1, 15.2) | 12.2 (10.9, 13.5) | 12.5 (11.3, 13.7) |
| 4+ | 11.0 (9.9, 12.1) | 19.1 (18.0, 20.2) | 24.0 (22.3, 25.7) | 25.3 (23.8, 26.8) |
| Threat, Mean (SD) | 1.05 (1.12) | 1.36 (1.57) | 1.24 (1.39) | 1.29 (1.43) |
| Deprivation, Mean (SD) | 0.59 (0.76) | 0.82 (1.11) | 0.93 (0.89) | 0.98 (0.93) |
| Maltreatment, Mean (SD) | 0.60 (0.81) | 0.75 (1.11) | 1.07 (1.28) | 1.09 (1.29) |
| Household dysfunction, Mean (SD) | 0.95 (1.00) | 1.27 (1.41) | 1.10 (1.15) | 1.17 (1.21) |
| Bullying, % (95%CI) | 22.2 (20.8, 23.7) | 28.5 (27.1, 30.0) | 51.5 (49.5, 53.5) | 51.1 (49.4, 52.8) |
| Anxiety, % (95%CI) | 9.7 (8.7, 10.7) | 19.3 (17.1, 21.5) | 23.7 (22.0, 25.4) | 23.7 (22.2, 25.3) |
| Depression, % (95%CI) | 7.5 (6.7, 8.5) | 17.4 (15.1, 19.7) | 16.5 (15.1, 18.1) | 17.1 (15.8, 18.5) |

ACE: adverse childhood experiences; SD: standard deviation; 95%CI: 95% confidence interval

### Prevalence of ACEs, school experiences and anxiety and depression

The prevalence of ACEs in both ALSPAC and the 2004 Pelotas Birth cohort is presented in Figure 1. A higher prevalence of ACEs was usually observed in Pelotas; the exceptions were physical abuse, domestic violence, and parental mental illness, which were higher in ALSPAC, and criminal conviction, which was similar in both cohorts. A higher ACE score was also observed in Pelotas, where 25% reported having experienced 4+ ACEs compared to 19% in ALSPAC. Generally, females reported a higher prevalence of ACEs than males in both cohorts; the only exception was observed in ALSPAC for emotional neglect, which was higher in males (26.9%) than in females (23.3%) (Supplementary Figure 3). Sex differences were more evident in Pelotas; e.g., the prevalence of 4+ ACEs was 32.3% in females and 18.6% in males in Pelotas, whilst the corresponding in ALSPAC was 20.6% and 17.4%, respectively.

**Figure 1.**
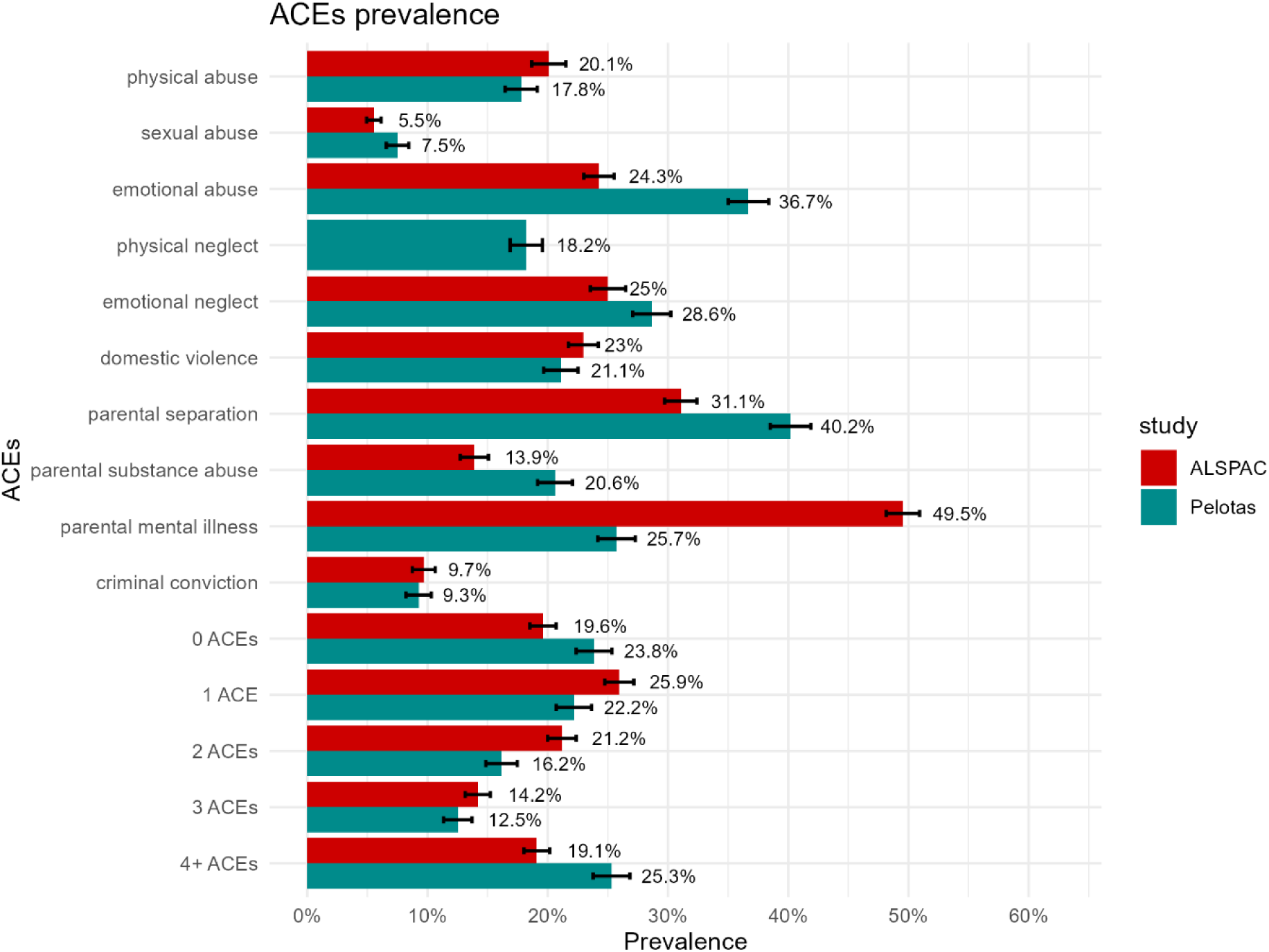
Prevalence of adverse childhood experiences (ACEs) in ALSPAC and the 2004 Pelotas Birth Cohort.

Bullying victimisation was more common in Pelotas (51.1%) than in ALSPAC (28.5%), with overt bullying being the most common bullying sub-type in ALSPAC (25.4%) and verbal victimisation the most common in Pelotas (37.9%) (Figure 2). In both studies, bullying was more frequently reported by males, except for relational bullying in ALSPAC and social manipulation in Pelotas, which were more reported by females (Supplementary Figure 4). Regarding school environment, six factors were identified in ALSPAC (Supplementary Table 5), from which two were discarded for being more related to feelings at school and therefore less informative about the school context. The four retained factors were named “School disengagement”, “Disconnectedness to school/students”, “Poor teacher’s support”, and “Distress”. In Pelotas, four factors were identified and these were named “Lack of safety”, “Peer aggression”, “Lack of clear/fair boundaries”, and “Disconnectedness to students” (Supplementary Table 6).

**Figure 2.**
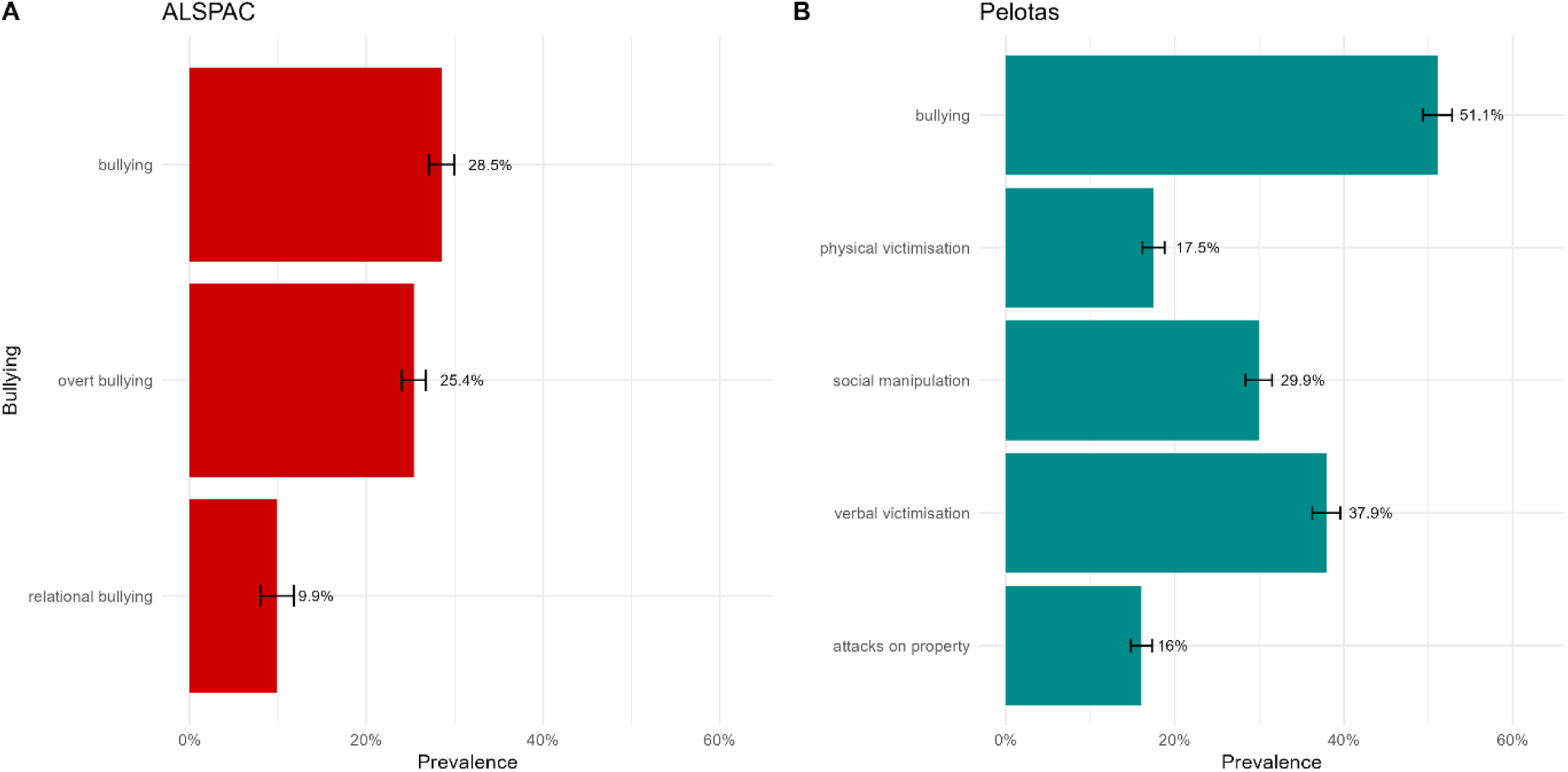
Prevalence of bullying in ALSPAC and the 2004 Pelotas Birth Cohort.

The prevalence of anxiety was lower in ALSPAC (19.3%) than in Pelotas (23.7%), whilst the prevalence of depression was similar in both cohorts (17.1% and 17.4%, respectively) (Table 1). In ALSPAC, the prevalence of anxiety was similar in males and females and the prevalence of depression was higher in males, whilst in Pelotas both anxiety and depression were higher in females (Supplementary Figure 5).

### Associations of ACEs and school experiences with anxiety and depression

ACEs were generally associated with higher risk of bullying and poorer school environment (higher scores) in both ALSPAC and Pelotas, though some confidence intervals spanned the null (Supplementary Tables 7-10). An exception to the pattern was observed in Pelotas for associations with disconnectedness to students, in which ACEs were associated with lower levels of disconnectedness (Supplementary Table 10).

ACEs were overall associated with a higher risk of anxiety and depression in both cohorts, with stronger associations observed in Pelotas (Figure 3, Supplementary Table 11). E.g., the OR for anxiety was 1.90 (95%CI 1.36, 2.64) for 4+ ACEs in ALSPAC and 6.29 (95%CI 4.66, 8.49) in Pelotas and for depression it was 2.50 (95%CI 1.76, 3.54) and 7.26 (95%CI 5.02, 10.49), respectively. In both cohorts the association was similar between threat and deprivation ACEs with anxiety and depression, and whilst results were also similar for anxiety, the association between maltreatment ACEs and depression was slightly stronger than for household dysfunction ACEs and depression (Figure 3, Supplementary Table 11).

**Figure 3.**
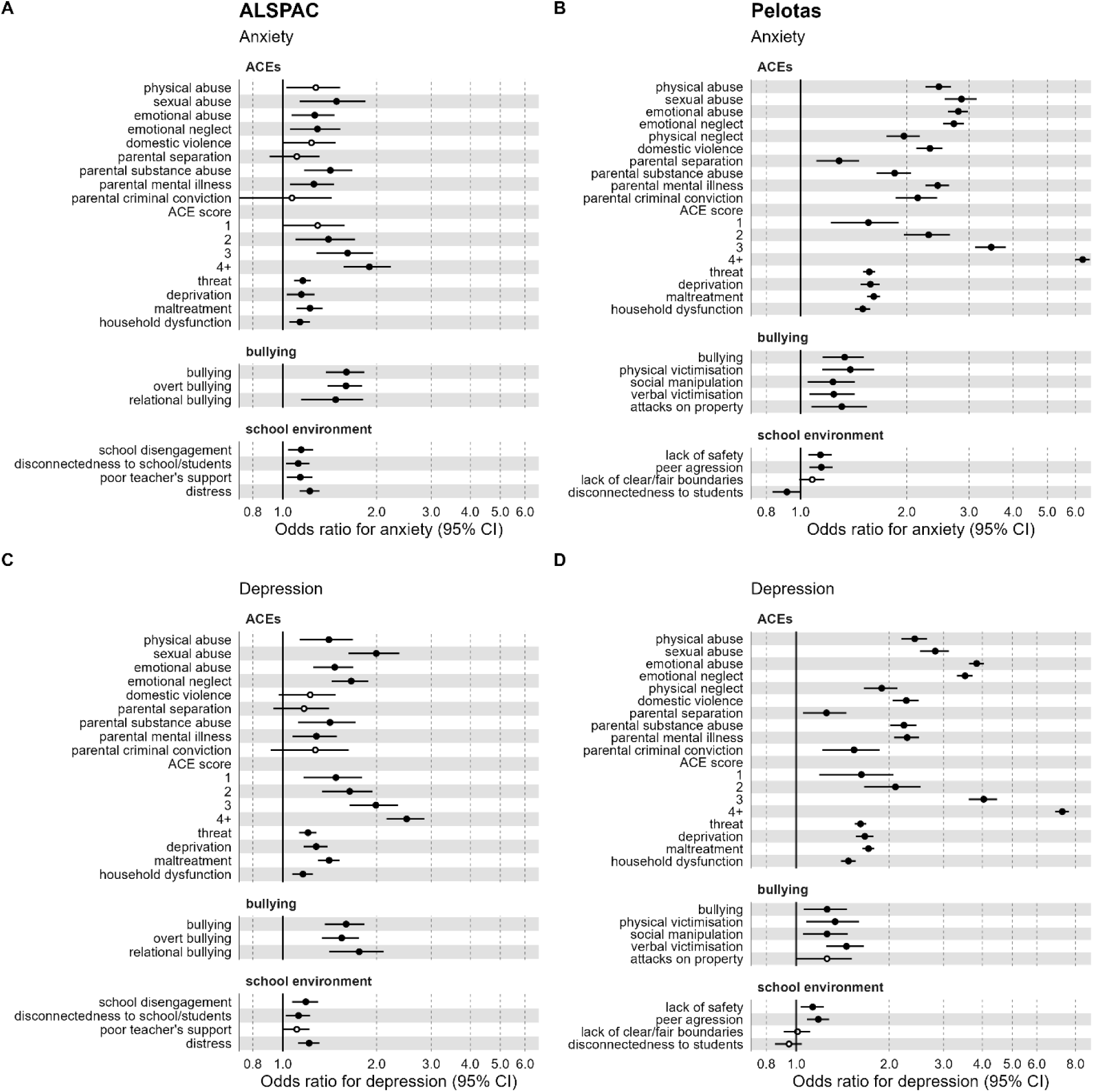
Association of adverse childhood experiences (ACEs) and school experiences with anxiety and depression in ALSPAC and the 2004 Pelotas Birth Cohort. A: Associations of ACEs and school experiences with anxiety in ALSPAC. B: Associations of ACEs and school experiences with anxiety in Pelotas. C: Associations of ACEs and school experiences with depression in ALSPAC. D: Associations of ACEs and school experiences with depression in Pelotas. Estimates for threat, deprivation, maltreatment and household dysfunction ACEs should be interpreted as change in odds ratio (OR) per 1-point increase in the score of these ACEs categories. For school environment, estimates should be interpreted as change in OR per 1-standard deviation increase in the score for each factor.

School experiences, both bullying and poorer school environment, were also associated with higher risk of anxiety and depression. The only exception to this pattern was disconnectedness to students in Pelotas, which was associated with lower risk of anxiety (Figure 3, Supplementary Table 11). Overall, there was little evidence to suggest that associations of ACEs and school experiences with anxiety and depression differed by sex, though some exceptions were observed, particularly in Pelotas (Supplementary Table 12). Where there was evidence of effect modification by sex, associations were generally stronger in females.

### Moderation by school experiences in the association between ACEs and anxiety and depression

Participants who experienced both ACEs and poor school experiences generally had the highest odds of anxiety and depression compared with those who did not experience ACEs and did not have poor school experiences (Supplementary Tables 13 and 14). However, the magnitude of these associations was typically lower than would be expected if the effects of ACEs and poor school experiences accumulated. In ALSPAC, effect sizes were often similar across the three exposed groups (ACEs only, poor school experiences only, and both ACEs and poor school experiences), whereas in Pelotas, associations among participants who experienced both ACEs and poor school experiences were frequently similar in magnitude to those observed among participants who experienced ACEs only. Figure 4 illustrates this pattern using ACEs and bullying as an example. In ALSPAC, the OR for anxiety was 1.65 (95%CI 1.29, 2.12) among those who experienced bullying only, 1.33 (95%CI 0.98, 1.81) among those who experienced physical abuse only, and 1.82 (95%CI 1.18, 2.82) among those who experienced both physical abuse and bullying, compared with participants exposed to neither. In Pelotas, the corresponding estimates were OR 1.36 (95%CI 1.11, 1.68), OR 2.87 (95%CI 2.10, 3.94), and OR 2.90 (95%CI 2.19, 3.84), respectively.

**Figure 4.**
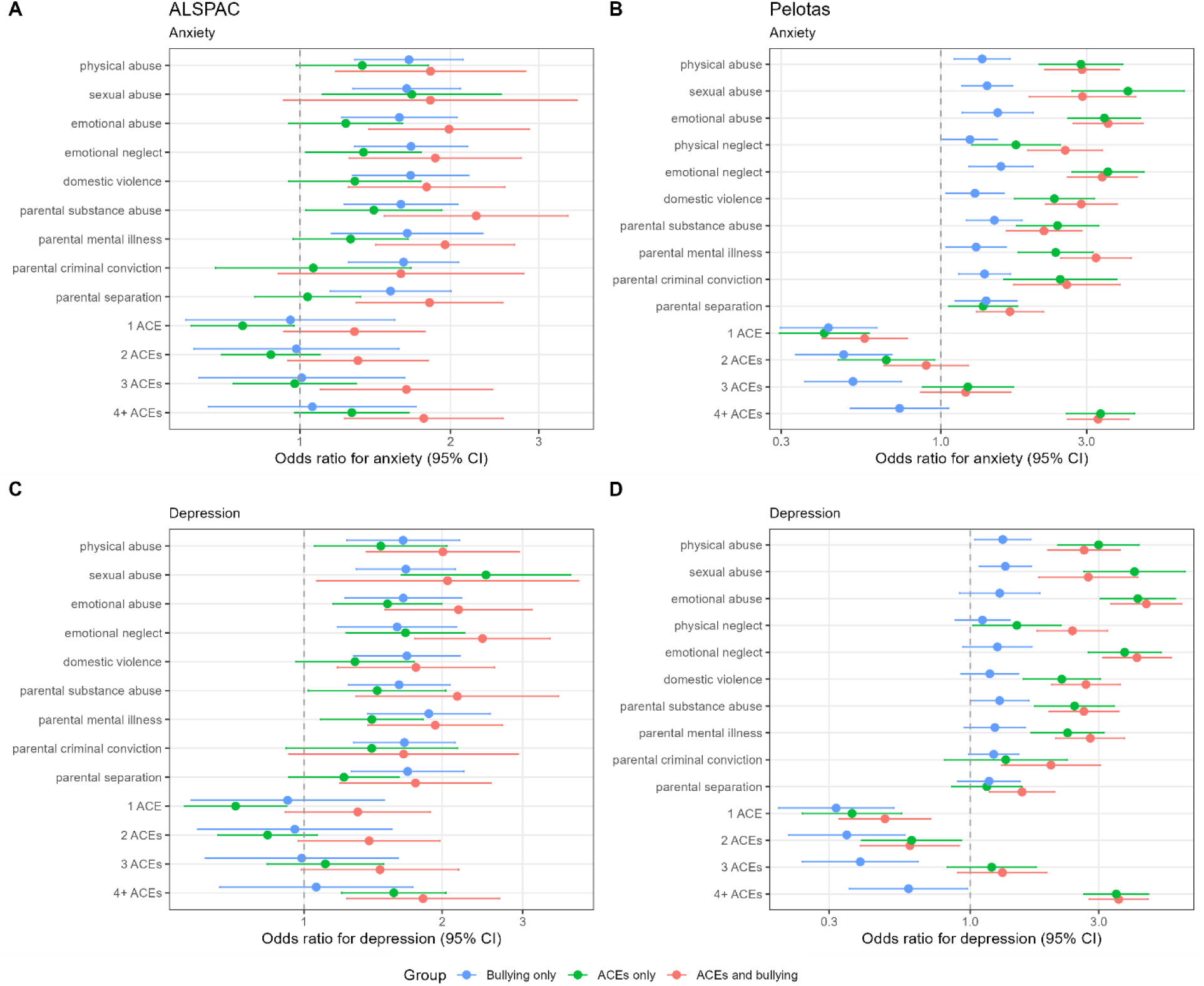
Associations of adverse childhood experiences and bullying groups with anxiety and depression in ALSPAC and the 2004 Pelotas Birth Cohort

There was little evidence that school experiences moderated the association between ACEs and anxiety or depression (Supplementary Tables 15 and 16). A few exceptions were observed in Pelotas, especially for associations with anxiety. The overall pattern of very little evidence of effect modification was consistent on both the multiplicative and the additive scale. In the few instances when confidence intervals provide evidence of effect modification by school experiences, the moderation was in the opposite direction than hypothesised, i.e., the association between ACEs and anxiety and depression was weaker in those who experienced bullying compared to those who did not, and in those who had a poorer school experience compared to those who had a better school experience (Supplementary Table 16). Some examples of moderation by school experiences in the association between ACEs and anxiety in Pelotas are presented in Figure 5. E.g., those who experienced sexual abuse and did not experience bullying had OR for anxiety 4.10 (95%CI 2.68, 6.29), whilst those who experienced sexual abuse and bullying had OR 2.07 (95%CI 1.38, 3.10).

**Figure 5.**
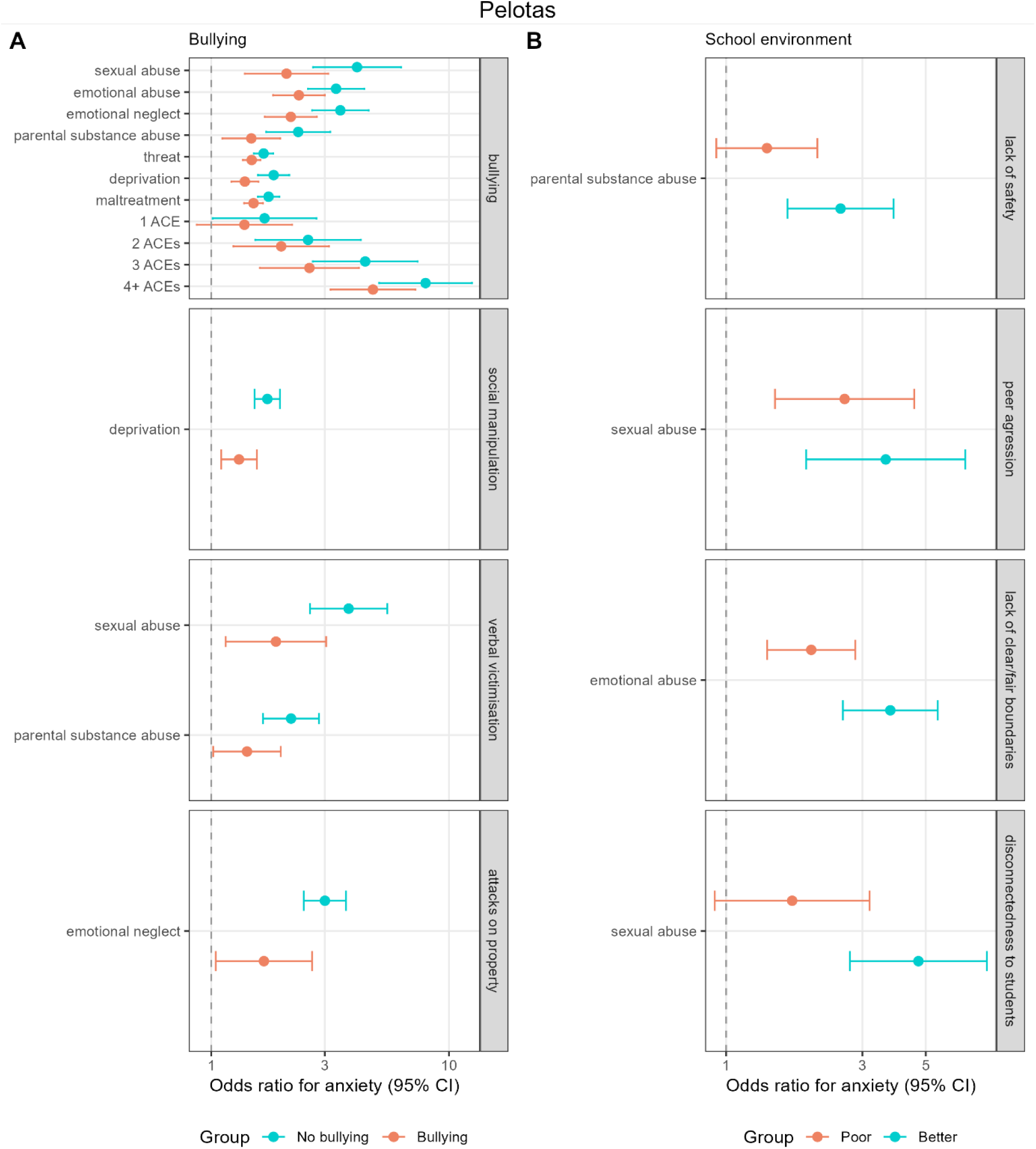
Moderation by school experiences in the association between adverse childhood experiences and anxiety in the 2004 Pelotas Birth Cohort Estimates for threat, deprivation, maltreatment and household dysfunction ACEs should be interpreted as change in odds ratio (OR) per 1-point increase in the score of these ACEs categories

Overall, there was little evidence to suggest sex differences in the moderation by school experiences in the association between ACEs and anxiety and depression (Supplementary Table 17).

### Complete case analyses

Results from the complete case analyses were overall similar in direction and magnitude to those from the main analysis using multiple imputation (Supplementary Tables 18-26). However, evidence of effect modification by school experiences was more frequently observed in the complete-case analyses than in the main analyses using multiple imputation, particularly in ALSPAC (Supplementary Tables 24 and 26).

## Discussion

This study assessed the associations of ACEs and school experiences with anxiety and depression in early adulthood in two different socioeconomic and cultural settings: the UK and Brazil. The prevalence of ACEs, bullying and anxiety was higher in Brazil and overall, the magnitude of the associations of ACEs and school experiences with anxiety and depression was stronger in Brazil than in the UK. Although those who experienced both ACEs and poor school experiences had the highest ORs of anxiety and depression, there was little evidence that school experiences moderated associations between ACEs and anxiety and depression.

A higher prevalence of ACEs in lower income settings has been consistently reported in the literature.^[1, 32]^ Our results followed this same pattern, with a few exceptions: the prevalence of physical abuse, domestic violence, and parental mental illness was higher in the UK than in Brazil, and the prevalence of criminal conviction was similar in both studies. However, careful consideration is needed in this comparison given the definition and information used in each study was considerably different. E.g., the higher prevalence of parental mental illness in the UK can likely be explained by how it was assessed; whilst a comprehensive longitudinal assessment was carried out in ALSPAC (with information for both parents captured by more than 80 questions assessed from pregnancy to 18 years), a single question relating to a family member was used in Pelotas, which is likely to have underestimated the prevalence of parental mental illness in this cohort. Sex differences in the occurrence of ACEs were observed, and a higher prevalence was often observed in females, particularly in Pelotas. Our results corroborate findings from previous studies and reports,^[33–36]^ in which females reported a higher prevalence of adversities. However, although many studies have reported sex differences in the prevalence of ACEs, the pattern is not always clear or evident.^[1, 32, 35, 37, 38]^ In Pelotas, females also reported a higher prevalence of ACEs which are not often found to differ by sex, such as parental substance abuse, parental divorce or separation, and parental mental illness. It is possible that socio-cultural factors might also play a role in the different reporting of adversities by females and males in Brazil.

Bullying victimisation was also more prevalent in Brazil than in the UK, with a higher occurrence in males in both cohorts. Previous studies have shown that bullying is more frequent in more socioeconomically deprived settings and in males.^[39]^ The contextual difference in bullying prevalence observed here might be not only due to socioeconomic differences between Brazil and the UK but might also reflect differences in cultural and social norms between the countries, which may influence the level of social acceptability of bullying victimisation.^[39]^ Regarding school environment, four factors were identified in both cohorts, though their differences, mainly due to the different questions asked in each study, do not allow direct comparison.

In both ALSPAC and Pelotas, family-based ACEs and poorer school experiences were associated with higher risk of anxiety and depression, and associations were generally stronger in Pelotas. These findings corroborate previous evidence ^[4, 11, 12, 40, 41]^ and expand by bringing data from a middle-income country, showing a stronger association in this setting than in a HIC. Those living in an environment with less resources (i.e., more material deprivation, financial instability, and poverty) are more likely to experience ACEs, and both ACEs and lack of resources might interplay in generating risk of poor health outcomes, including mental health, as suggested by previous studies in HIC.^[42, 43]^ Evidence on the association between ACEs and mental health in LMICs is scarce and our results support a higher burden of ACEs on anxiety and depression in a more deprived setting. Other factors, such as cultural context and historical period might also contribute to this finding. Although previous studies have found different associations of threat and deprivation ACEs ^[23]^ and of maltreatment and household dysfunction ACEs with mental health ^[24, 25]^, we found that associations were mainly similar, with stronger associations observed for maltreatment and depression than for household dysfunction and depression. The association between school experiences and mental health has also been little explored in LMICs, and our results show that associations show a similar direction than observed in previous studies from HICs^[10–12]^ and suggest that the magnitude of the association might be greater. However, an unexpected result was observed in Pelotas with disconnectedness to students; ACEs were negatively associated with this factor of the school environment, and it was associated with a lower risk of anxiety. Further exploration of this finding, including whether it could potentially relate to conduct disorder, is warranted.

Although the risk of anxiety and depression was highest in those who experienced both ACEs and poor school experiences, there was little evidence that school experiences modified the association between ACEs and anxiety and depression. In the few instances when analyses suggested evidence of moderation, the direction of the effect modification was in the opposite direction to that hypothesised, i.e. those who experienced family-based ACEs and bullying and/or poor school experiences had a lower risk of anxiety and depression than those who experienced family-based ACEs but did not experience bullying and/or had more positive school experiences. However, we did not find consistent or strong evidence for this direction of effect modification, so results should be interpreted with caution. Previous studies have suggested that childhood adversities arising in other settings, such as the school, may result in cumulative risks to health in children who experienced ACEs,^[16, 44–47]^ though evidence of interaction is not always observed.^[44, 46]^ Overall, our data from two very different socioeconomic and cultural settings suggest that exposure to adversities in family and school contexts might affect mental health independently, but that adversity in one context might not exacerbate the effects of adversity in the other context.

### Strengths and limitations

This study used prospective data from two birth cohorts from distinct socioeconomic and cultural settings and contributes evidence on the association between ACEs and mental health in a middle-income country, where evidence is limited, and also compares the association with a HIC. We used similar ACEs in both studies, as well as validated measures of anxiety and depression, a comparable set of confounders, and information on school experiences assessed at similar ages. We examined not only an ACE score, but also individual ACEs and other ACEs classifications, such as threat, deprivation, maltreatment and household dysfunction, as well as different sub-types of bullying victimisation. We also explored interactions between ACEs and school experiences in the association with anxiety and depression and whether associations differed by sex.

However, there are several limitations which should be considered. There was attrition in both cohorts, particularly in ALSPAC. We used multiple imputation to deal with missingness and reduce selection bias. Overall, results were similar to the complete case analysis, though some differences were observed mostly in ALSPAC, but these followed the direction expected given the pattern of missingness observed in this cohort. Although the same ACEs were measured in both cohorts (with exception of physical neglect), the way in which these were assessed differed considerably regarding the questions asked, source of information and timing, and therefore direct comparisons should be interpreted cautiously. That said, there is no gold standard to assess ACEs and studies using different data sources often have this limitation. Similarly, although information on school experiences, including bullying victimisation and perception of the school environment, were available at similar age in both studies, the questions used differed substantially and were not directly comparable. These school experiences were assessed in a single timepoint, around age 11, and understanding the persistence of the school experiences over time, as well as other family and peer-related factors, can help have a better picture of the overall school context and its potential influence on later risk of anxiety and depression. We included sexual abuse as a family-based ACE, but do not have sufficient data to determine whether the abuse occurred in the household or in another context.

### Conclusions

Adversity in both the family and school context is associated with higher risk of anxiety and depression in both the UK and Brazil, with stronger associations observed in the latter. Family and school adversity both influence anxiety and depression, but we did not find evidence that adversity in one context amplifies the mental health consequences of adversity occurring in the other.

## Data Availability

The informed consents obtained from ALSPAC and the 2004 Pelotas Birth Cohort participants do not allow the data to be made available through any third party maintained public repository. Supporting data are available from ALSPAC on request under the approved proposal number B4518. Full instructions for applying for data access can be found here: http://www.bristol.ac.uk/alspac/researchers/access/. The ALSPAC study website contains details of all available data (http://www.bristol.ac.uk/alspac/researchers/our-data/). Applications to the 2004 Pelotas Birth Cohort data can be made by contacting the principal investigators of the cohort (see http://www.epidemio-ufpel.org.br/site/content/faculty/ for a list of key faculty members) and filling the application form for the Pelotas Birth Cohorts available at [http://www.epidemio-ufpel.org.br/site/content/estudos/formularios.php].

