## Supplementary material for "The modifying role of school experiences in the association between adverse childhood experiences and anxiety and depression: data from two birth cohorts in the UK and Brazil"

### Supplementary methods

#### Adverse childhood experiences (ACEs)

The Avon Longitudinal Study of Parents and Children (ALSPAC) has extensive information on adverse childhood experiences (ACEs), which were assessed at many different time points from pregnancy up to age 18 years from various informants (mother, mother’s partner and child) and using different methods (clinic assessments and questionnaires).[1] The questions used to assess ACEs have been detailed in a previous publication (see Supplementary Tables 1 and 2 in Houtepen et al.).[1] The 2004 Pelotas Birth Cohort has information on ACEs assessed via self-reported questionnaires applied to the adolescents at ages 15 and/or 18 years.[2] The questions used to assess ACEs are detailed in Supplementary Table 1.

For secondary analyses, ACEs were classified as threat or deprivation and maltreatment or household dysfunction. Threat ACEs were considered physical abuse, sexual abuse, emotional abuse, domestic violence, substance abuse by parents, and parental mental illness or attempt of suicide. Deprivation ACEs were considered emotional neglect, parental separation, parental criminal conviction and financial difficulties. Maltreatment included five ACEs: physical abuse, sexual abuse, emotional abuse, physical neglect and emotional neglect. Household dysfunction included five ACEs: domestic violence, substance abuse by parents, parental mental illness or attempt of suicide, parental separation and parental criminal conviction. For financial difficulties, used as one of the deprivation ACEs, the same definition used in Houtepen et al.[1] was used for the analysis in ALSPAC. In Pelotas, financial difficulties were considered as family income of less than 1 minimum wage, assessed at baseline. A cumulative score within each ACE category was calculated and analysed as a continuous score.

#### Moderators

Information on moderators, which included perception of the school environment and bullying victimisation, were asked in both cohorts at around 11 years of age. In ALSPAC, a set of 40 questions about the school environment at primary school has been asked (Supplementary Table 2). An exploratory factor analysis was then conducted and the factors obtained were used in the analysis to represent the school environment. Participants also answered a modified version of the Bullying and Friendship Interview Schedule (BFIS),[3] which had questions about bullying victimisation and perpetration in the past 6 months, with five questions pertaining to their experience of overt bullying and four questions pertaining to relational bullying. Overt victimisation directly involves harm received from physical aggression, verbal bullying, or threats, whilst relational victimisation is an indirect and covert form of bullying that isolates or ostracises victims by manipulating social relationships, such as spreading gossip or rumour. We used only questions related to bullying victimisation in this study (Supplementary Table 2). Bullying victimisation was defined as the presence of either overt or relational bullying (at least one of the behaviours in each category occurred repeatedly or very frequently). In secondary analyses, overt and relational bullying were explored separately.

In the 2004 Pelotas Birth Cohort, 11 questions on the school environment have been asked (Supplementary Table 2). As in ALSPAC, an exploratory factor analysis was conducted to represent the school environment. Bullying was measured using the multidimensional peer victimisation scale (MPVS),[4] a 16-item scale measuring the frequency of bullying victimisation in the previous month within four sub-scales: physical victimisation, social manipulation, verbal victimisation, and attacks on property. Physical victimisation measures direct physical harm, such as being punched, kicked, or pushed. Verbal victimisation measures verbal abuse, such as name-calling, insults, or being mocked. Social manipulation measures indirect relational aggression, such as peers spreading rumours or trying to turn others against the individual. Attacks on property measure damage to or theft of personal belongings by peers. Bullying victimisation was defined as answering “more than once” for at least one question. In secondary analyses, the different sub-scales of bullying were explored.

### Confounders

In ALSPAC, maternal age (complete years) was assessed at enrolment and age at delivery was calculated from the date of birth. Maternal and child’s ethnicity was self-reported at enrolment and recoded into White and non-White. Maternal parity and parental social class were assessed at 18-weeks’ gestation. Parity was recoded into 1, 2, 3, 4, and 5+. Social class was recorded according to the 1991 Office of Population Censuses and Surveys (I Professional occupations, II Managerial and Technical occupations, III Non-manual skilled occupations, III Manual skilled occupations, IV Partly skilled occupations, and V Unskilled occupations) and the highest from paternal and maternal social class was used. Maternal education was assessed at 32-weeks’ gestation. It was based on the highest ongoing or completed education and classified as low, medium and high according to the International Standard Classification of Education

97/2011 (ISCED-97/2011). High education corresponded to short cycle tertiary, Bachelor, Masters, Doctoral or equivalent (ISCED2011: 5-8, ISCED-97: 5-6); medium education corresponded to upper secondary, or post-secondary non-tertiary (ISCED-2011: 3-4, ISCED-97: 3-4); and low education corresponded to no education, early childhood, pre-primary, primary, lower secondary or second stage of basic education (ISCED-2011: 0-2, ISCED-97: 0-2). Financial difficulties were assessed at 32-weeks’ gestation and based on whether the family had difficulty in affording food or heating or whether the mother has been homeless during pregnancy. Child’s sex was obtained from the birth notification at enrolment. Age at outcome assessment (complete years) was calculated from date of birth and date of attendance at the research clinic.

In the 2004 Pelotas Cohort, maternal age, maternal ethnicity, parity, education, family social class, family income, child’s sex and ethnicity were assessed at recruitment. Maternal age was assessed in complete years. Maternal and child’s ethnicity were self-reported and recoded as White, Black, Brown or Other. Parity was recoded into 1, 2, 3, 4, and 5+. Maternal education was recorded as number of years of highest level of formal schooling completed, and recoded into low, medium and high according to the ISCED-97/2011. Family social class was measured using the National Economic Indicator (*Indicador Econômico Nacional* [IEN]), a wealth score which considers household assets and household head’s education; this index was divided into quintiles. Family income was self-reported and considered the total household income in the previous month; it was divided into quintiles. Child’s sex was recorded at baseline. Age at outcome assessment (complete years) was the age at attendance at the research clinic.

#### Multiple imputation

Auxiliary variables for the imputation models included socioeconomic indicators (e.g., mother’s marital status, maternal smoking, paternal education, birthweight) and behavioural factors (e.g., parental mental health/use of antidepressants, parental alcohol use, intimate partner violence) associated with missingness, and additionally previous measures of mental health were also used as auxiliary variables for the missing outcomes.

### Ethical Considerations

Ethical approval for ALSPAC was obtained from the ALSPAC Ethics and Law Committee and the Local Research Ethics Committees. Informed consent for the use of data collected via questionnaires and clinic assessments was obtained from participants following the recommendations of the ALSPAC Ethics and Law Committee. Consent for biological samples has been collected in accordance with the Human Tissue Act (2004).

In all phases of the 2004 Pelotas Birth Cohort study, ethics approval was obtained from the Medical School Ethics Committee of the Federal University of Pelotas and the University of São Paulo, and full informed consent was provided by parents or legal guardians. Written informed consent was also provided by the adolescents. Consent for collection of biological samples was obtained in accordance with the Human Tissue Act (2004).

### Acknowledgements


We are extremely grateful to all the families who took part in this study, the midwives for their help in recruiting them, and the whole ALSPAC team, which includes data collection staff, data and administrations staff, technical managers and the technical staff with the Bristol Bioresource Laboratory, based within the University of Bristol.

This manuscript includes data from the study "Pelotas Birth Cohort, 2004" conducted by Postgraduate Program in Epidemiology at *Universidade Federal de Pelotas*, with the collaboration of the Brazilian Public Health Association (ABRASCO - *Associação Brasileira de Saúde Coletiva*).


### Data availability and access

The informed consents obtained from ALSPAC and the 2004 Pelotas Birth Cohort participants do not allow the data to be made available through any third party maintained public repository. Supporting data are available from ALSPAC on request under the approved proposal number B4518. Full instructions for applying for data access can be found here: http://www.bristol.ac.uk/alspac/researchers/access/. The ALSPAC study website contains details of all available data (http://www.bristol.ac.uk/alspac/researchers/our-data/).

Applications to the 2004 Pelotas Birth Cohort data can be made by contacting the principal investigators of the cohort (see http://www.epidemio-ufpel.org.br/site/content/faculty/ for a list of key faculty members) and filling the application form for the Pelotas Birth Cohorts available at [http://www.epidemio-ufpel.org.br/site/content/estudos/formularios.php].

### Patient and Public Involvement and Engagement (PPIE)

The role of social mechanisms in the association between ACEs and mental health has been discussed with the Triple A Young Person Advisory Group (YPAG) in two meetings (October and December 2025). Information about the YPAG can be found in <https://triplea.blogs.bristol.ac.uk/ypag/>.

Firstly, the social mechanisms planned to be assessed in the Triple A Project were introduced and the group discussed about their importance to mental health and whether and how certain mechanisms might influence one another. In a second meeting, questions available in both ALSPAC and the 2004 Pelotas Cohort for each social mechanism were presented and the young people discussed how well the questions represented the social mechanisms and potential difficulties in comparing these in the different settings (considering social, economic and cultural differences).

School experiences have been highlighted by the young people as an important factor contributing to their lived experience of anxiety and was therefore chosen to be the focus of this manuscript. The interaction between other social mechanisms has also been emphasised, and this will be explored in a future project.

### Deviations from analysis plan

We initially planned to assess only the ACE score in the primary analysis, and individual ACE and other different categorisations of ACEs would be assessed in secondary analysis. We decided to also include individual ACEs in the primary analysis, keeping other ACE categorisations (threat, deprivation, maltreatment and household dysfunction) in secondary analysis.

For school experiences, the initial plan was to use in the analysis the two items that loaded the most strongly onto each factor. We have decided to use the factor scores instead to capture a better representation of the school environment. We planned to generate a summary score for school experiences but given the different number and type of questions asked in both studies we felt that the score would not be a good indicator.

We did not anticipate performing formal statistical comparison between estimated in both cohorts. After comments from co-authors, we included Wald tests for differences between log odds ratios.

In the analysis plan we thought to use a p-value $<0.10$ for evidence of interaction. However, we opted to use a nominal significance threshold ($p<0.05$) because a higher threshold would increase the chance of false positive interactions. At the planning stage, we did not consider exploring interactions in the additive scale. However, given interactions might be scale-dependent, we explored them in both the multiplicative and additive scales.

To aid interpretation of the moderation results, we created mutually exclusive categories of ACEs and school experiences (no ACEs and better school experiences, ACEs only, poor school experiences only, and both ACEs and poor school experiences) and assessed the association between these and anxiety and depression. This was not in the original analysis plan, but we felt it was important to better interpret the results obtained for the effect modification analyses.

We planned to assess genetic confounding as part of this project. However, given the already large scope of this study, we decided to explore genetic confounding of the association between ACEs and mental health in a separate study.

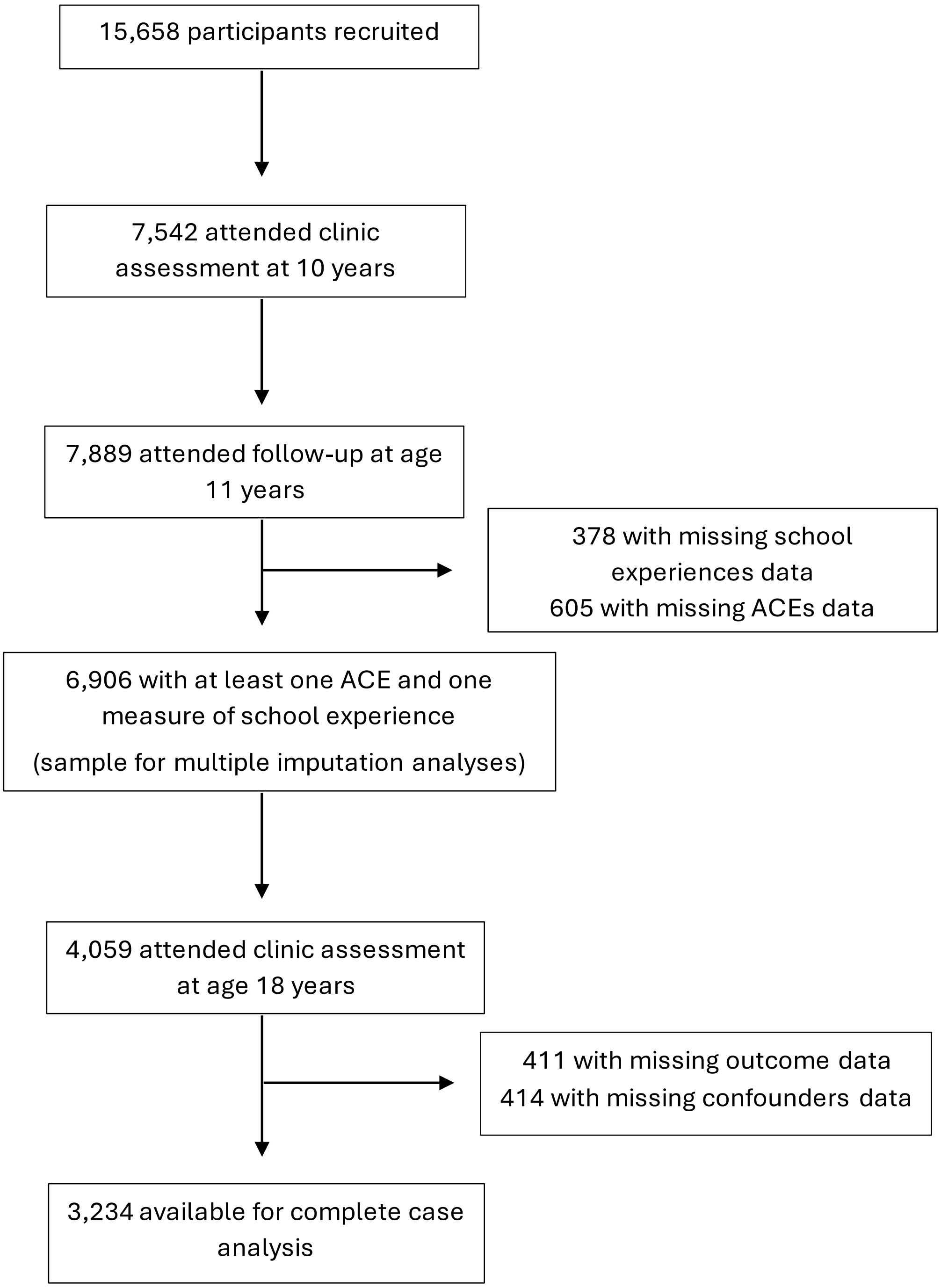


**Supplementary Figure 1.** Flow of participants in the Avon Longitudinal Study of Parents and Children.

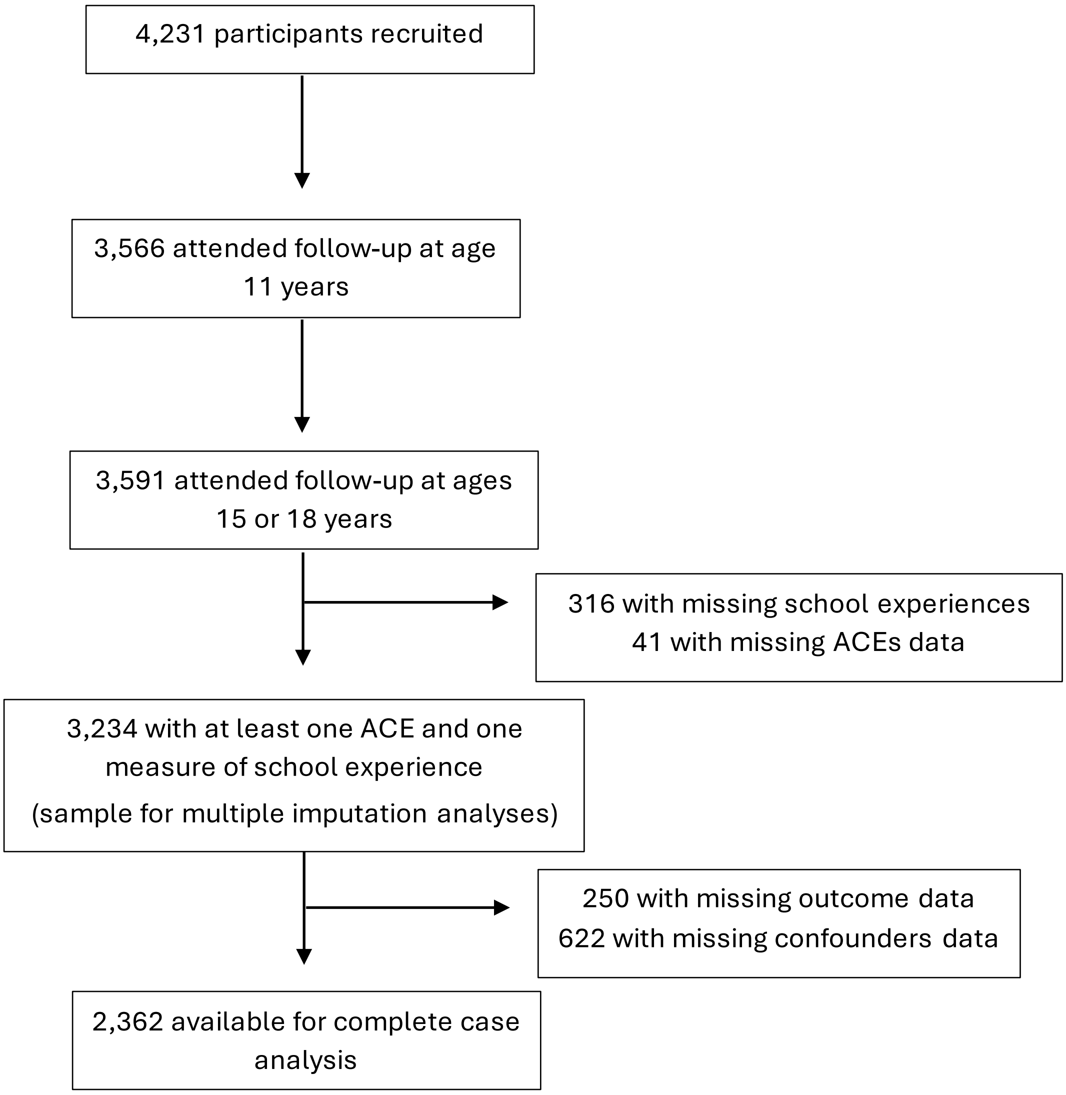


**Supplementary Figure 2.** Flow of participants in the 2004 Pelotas Birth Cohort.

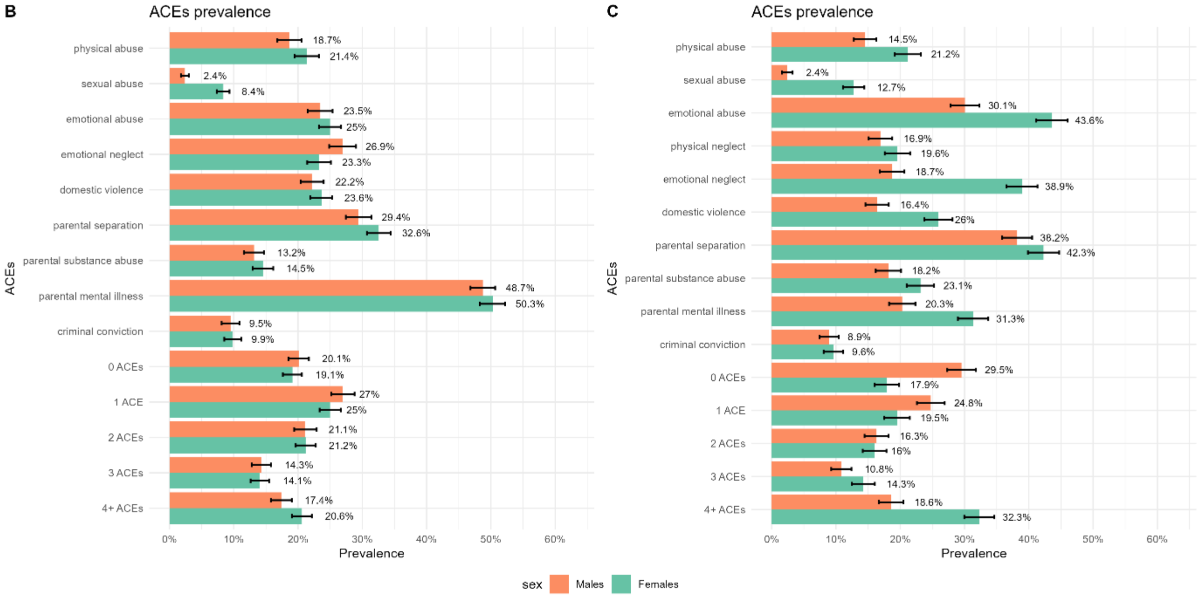


**Supplementary Figure 3.** Prevalence of adverse childhood experiences (ACEs) in ALSPAC and the 2004 Pelotas Birth Cohort, by sex.

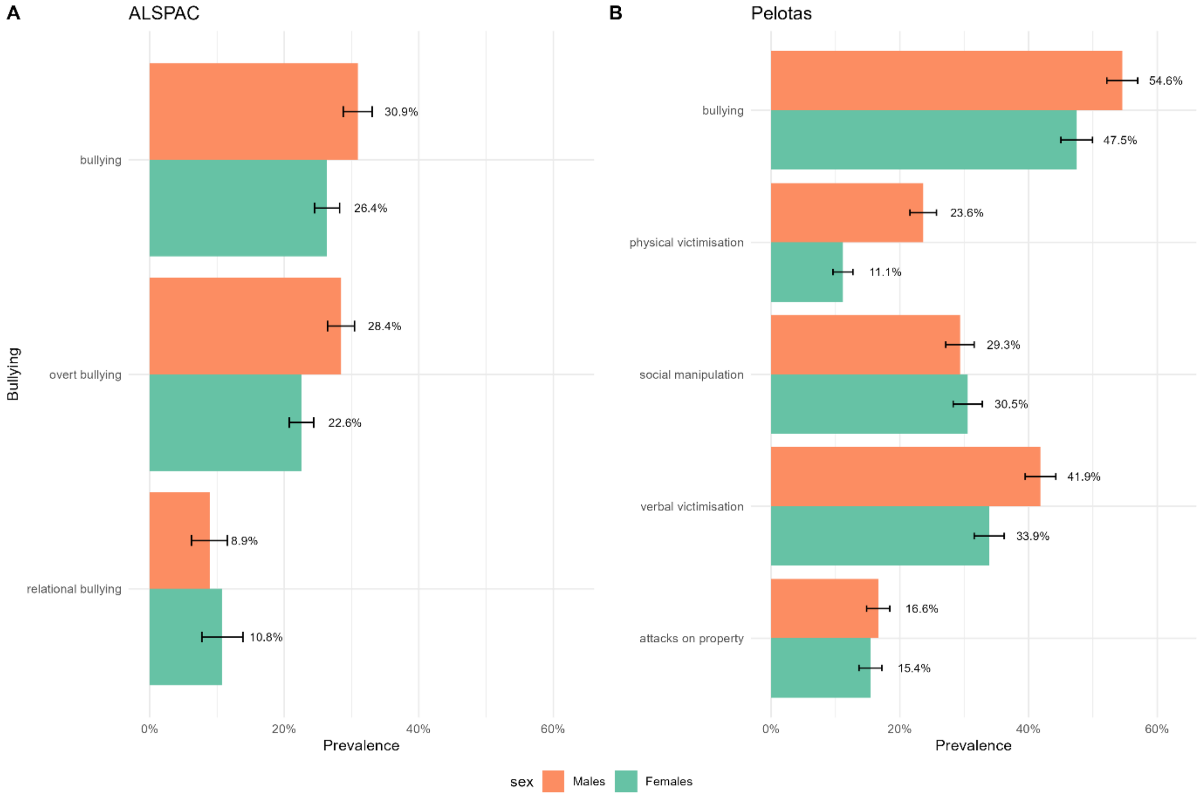



**Supplementary Figure 4.** Prevalence of bullying in ALSPAC and the 2004 Pelotas Birth Cohort, by sex.

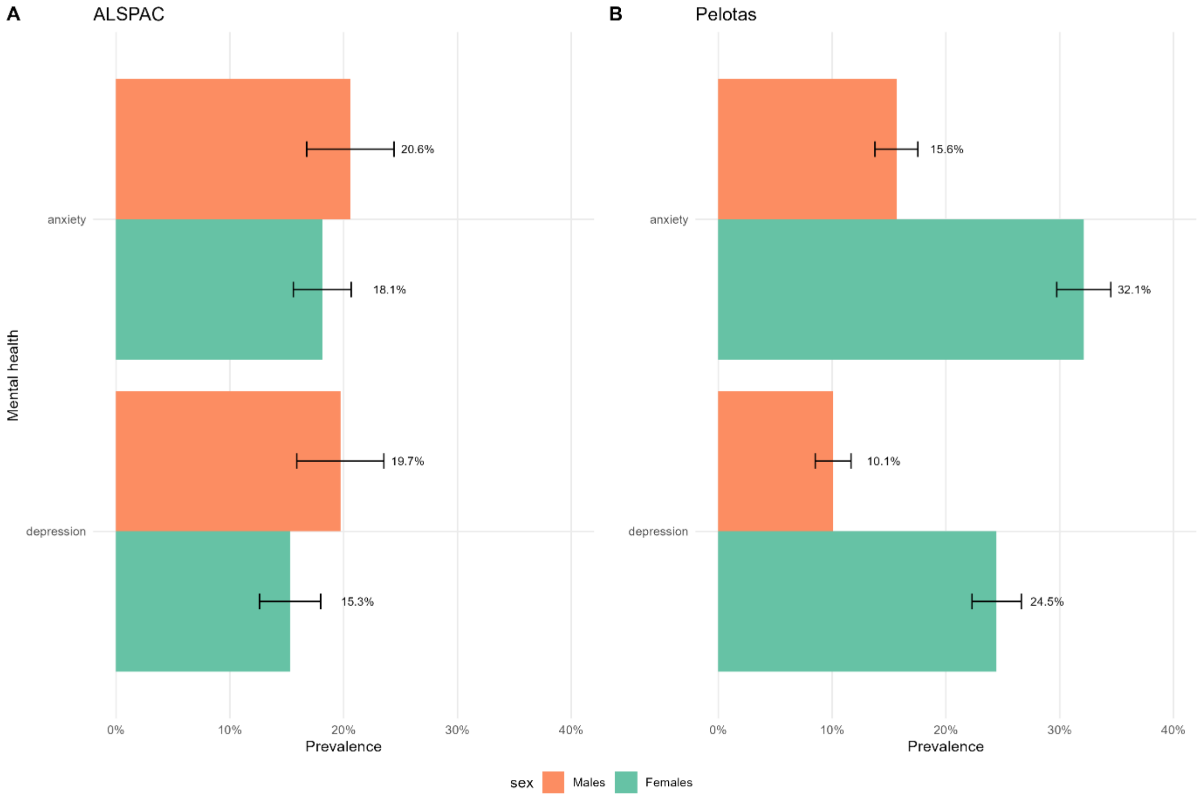


**Supplementary Figure 5.** Prevalence of anxiety and depression in ALSPAC and the 2004 Pelotas Birth Cohort, by sex.
